# Screen-Sim: A Simulation of Ten-Year CT Lung Cancer Screening Cohorts with Nodule-Level Data

**DOI:** 10.64898/2026.12.29.26371587

**Authors:** Bilal El Kaddouri, Pierre Alain Gevenois, Alexander A Bankier

**Affiliations:** Department of Radiology, UMass Memorial Health and UMass Chan Medical School, Pulmonary Artificial Intelligence and Radiomics Research Lab, 55 N Lake Ave, 01655 Worcester, USA; Department of Pulmonology, Hôpital Erasme, Université libre de Bruxelles, Belgium Corresponding author: Bilal El Kaddouri, Department of Radiology, UMass Memorial Health and UMass Chan Medical School, 55 N Lake Ave, 01655 Worcester, USA

**Keywords:** Computer simulation, Early detection of cancer, Lung neoplasms, Multiple pulmonary nodules, Tomography (x-ray computed)

## Abstract

**Background:** Lung cancer screening data at the participant and nodule level are often needed to plan screening programs and studies, but they are difficult to obtain. We developed Screen-Sim, a microsimulation generating participant– and nodule-level data for ten-year low-dose computed tomography (CT) screening in the United States, Europe, and Asia.

**Methods:** A nodule model was calibrated to published National Lung Screening Trial (NLST) data, locked, and used to generate cohorts for three geographical regions. Measured nodule size was adjusted to match published baseline rates of positive screening examinations (Lung-RADS 3 or higher in the United States). We simulated missed nodules and size-measurement errors, Lung-RADS v2022 categories, short-interval follow-up CT, PET/CT, biopsy, surgery, adherence to annual screening and follow-up, and symptomatic cancers diagnosed outside screening. To quantify random variation, each region was simulated 50 times with 10,000 participants.

**Results:** During model testing against five prespecified NLST endpoints, four met agreement limits and one failed narrowly (Lung-RADS sensitivity for cancer at annual rounds, 83.9% versus 78.6%). In the simulated United States cohorts, 9.7% of annual screening examinations were positive compared with 10% in the American College of Radiology registry. Median ten-year lung cancer diagnosis rates were 585, 471, and 447 per 100,000 person-years in the United States, Europe, and Asia, respectively.

**Conclusions:** Screen-Sim generates transparent, reproducible, and adjustable screening cohorts with nodule-level data and met agreement limits for four of five NLST endpoints. These cohorts do not replace real-world data but may help test data systems, plan studies, and explore nodule management strategies.

**Relevance statement:** Simulated screening cohorts with nodule-level data may help radiology departments and researchers test data systems, plan studies, and explore alternative nodule management strategies before real screening data are available.

**Key Points:**

- Access to participant– and nodule-level lung cancer screening data is limited.
- Screen-Sim generates ten-year screening cohorts and met agreement limits for four of five published trial endpoints.
- Synthetically generated screening cohorts may help test data systems, plan studies, and explore nodule management strategies.

## Background

Low-dose computed tomography (CT) screening reduces lung cancer mortality in high-risk populations [1, 2]. Screening programs are being implemented in North America, Europe, and Asia. Radiology departments and researchers who plan and coordinate these programs need participant-level data early to build and test reporting and data systems, to estimate the volume of follow-up CT scans and diagnostic procedures generated by the program, and to estimate how many participants a study must enroll to achieve adequate statistical power. However, real screening data are difficult to obtain because of privacy, consent, and data-sharing restrictions, and the trial datasets that can be requested each describe a specific population and screening schedule.

Existing simulation resources answer different questions (Electronic Supplementary Material [ESM] Table S1). The five lung cancer models of the Cancer Intervention and Surveillance Modeling Network (CISNET), which reproduce the outcomes of the National Lung Screening Trial (NLST) and the Prostate, Lung, Colorectal, and Ovarian Cancer Screening Trial, compare screening policies and report population outcomes such as incidence and mortality [3]. However, these models are not distributed as openly downloadable participant-level datasets. Synthea (The MITRE Corporation) generates synthetic electronic health records but does not simulate lung cancer screening, and the Virtual Lung Screening Trial simulates CT images in computational phantoms [4, 5].

We therefore developed Screen-Sim, a microsimulation that generates lung cancer screening cohorts with nodule-level data, anchored to and calibrated against published data. This report describes its design, its evaluation against published screening results, and its intended uses and limits.

## Materials and Methods

### Ethics

No human participants or patient data were used. Ethical approval and informed consent were therefore not required.

### Design

Screen-Sim is a seeded Monte Carlo microsimulation composed of nodule, reader, and participant models (Fig. 1). Version 1.0.0 was run with Python 3.12.3 (Python Software Foundation), NumPy 2.5.3, SciPy 1.18.1, and pandas 3.0.6. ESM Table S2 lists the 73 main model inputs with their sources and confidence ratings: high (n = 13, taken directly from a published study), moderate (n = 46, adapted from published studies), or low (n = 14, modeling assumption).

**Fig. 1.**
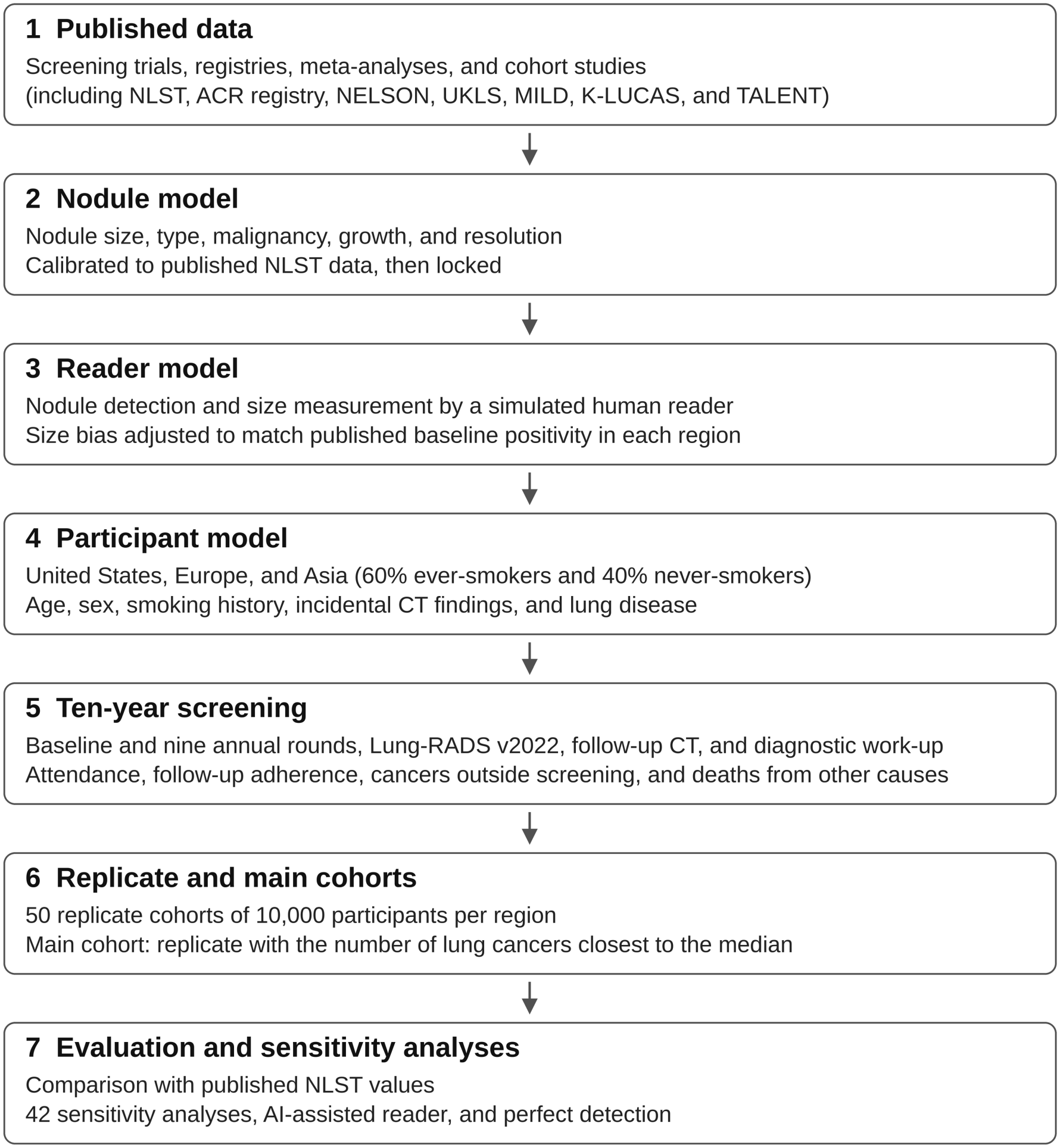
Workflow of Screen-Sim 1.0.0. The nodule, reader, and participant models were based on published data and combined to simulate ten years of annual screening in three geographical regions. No size bias was applied to Asian never-smokers. ACR, American College of Radiology; AI, artificial intelligence; K-LUCAS, Korean Lung Cancer Screening Project; Lung-RADS, Lung CT Screening Reporting and Data System; MILD, Multicentric Italian Lung Detection trial; NELSON, Dutch-Belgian randomized lung cancer screening trial; NLST, National Lung Screening Trial; TALENT, Taiwan Lung Cancer Screening in Never-Smoker Trial; UKLS, UK Lung Cancer Screening trial Workflow of Screen-Sim 1.0.

### Nodule model

The nodule model generates baseline and new nodules (appearing after baseline), including benign and malignant nodules too small to be detected (ESM Table S2). Participants with nodules had one to ten baseline nodules [6]. For each nodule, type (solid, part-solid, or non-solid), lobar location, total mean diameter, solid component diameter, and presence of spiculation were based on published distributions or assumptions (ESM Table S2). Nodule size was defined as the mean of the long– and short-axis diameters as recommended by the Fleischner Society [7]. Each nodule was simulated as malignant or benign based on its probability of malignancy, computed with the Brock model, adapted for this study and adjusted during calibration [8]. The Brock model does not include smoking history, whereas our cohorts include ever-smokers with different smoking histories and, in Asia, never-smokers. For ever-smokers, we therefore extended the Brock model with smoking variables (smoking status, cigarettes per day, years smoked, and years since quitting) from the PLCOm2012 lung cancer risk model to reflect the higher probability of cancer with heavier smoking. We also removed female sex from the model for ever-smokers to reflect the similar lung cancer incidence in men and women in the NLST [9, 10].

Nodule growth and resolution were based on published studies (ESM Table S2). Malignant nodules grew exponentially with lognormal volume-doubling times (VDTs) averaging 207 days for solid, 536 days for part-solid, and 669 days for non-solid nodules [11]. Growing malignant nodules not detected by screening could cause symptoms and be diagnosed outside screening. This probability was assumed to increase with nodule size (ESM Table S2). Seven percent of benign solid and part-solid nodules were set to grow for one to two years based on published data (ESM Table S2). Among benign nodules, 10% of baseline solid nodules, 55% of new solid nodules smaller than 500 mm³, and 67% of new subsolid nodules were set to resolve [12–14].

The nodule model was calibrated using a simulated NLST population. The parameters for nodule frequency, nodule size, and probability of malignancy were adjusted until the simulation matched published results as closely as possible. The published NLST data used for calibration were baseline nodule sizes, Lung CT Screening Reporting and Data System (Lung-RADS) 1.1 categories, first-year cancers by nodule size, new solid nodules and associated cancers, and screen-detected cancers at the first two annual rounds [1, 15–17]. The baseline probability of having a nodule was adjusted for the United States cohort to match the nodule prevalence of the simulated NLST population (60%; ESM Table S2). The nodule model was then locked.

### Reader model

A separate reader model simulated nodule detection and measurement. At each scan, nodules were detected by a simulated human reader with a probability that depended on nodule size and type. Detected nodules were documented when their measured diameter reached the reporting cutoff (ESM Table S2). Reader parameters were assumptions based on published studies: correlation of nodule detection between successive reads (ρ = 0.50), probability of finding a previously documented nodule that would otherwise be missed (0.90), increased odds of seeing a newly detected nodule when looking back at prior images (odds ratio 4.0), and probability of a second reader finding a nodule missed by the first reader in the European strata based on NELSON and the UK Lung Cancer Screening trial (UKLS) (0.10) [18–20].

The reader model simulated the measured nodule size, which differed from the true size generated by the nodule model. Measured mean diameter included a random intra-reader error with a standard deviation of 0.5 mm for non-spiculated and 0.9 mm for spiculated solid nodules, 0.5 mm for subsolid nodules, and 0.4 mm for the solid component of part-solid nodules based on published studies [21–23]. Measured volume included an independent multiplicative error with a standard deviation of 8.6% [22]. Inter-reader error and a minimal error (0.05 mm plus 3% of the diameter) were tested as sensitivity analyses (ESM Table S3). Measured VDT was computed between consecutive measurements of the same nodule at least 30 days apart, including short-interval follow-up CTs, and categorized as in NELSON (volume change of less than 25%, shrinkage, or VDT >600 days, >400–600 days, or ≤400 days) [24].

Measured diameters were then adjusted (size bias) to match only the published baseline positivity (the proportion of participants with a positive baseline CT as defined by each study) of the reference populations in the United States, Europe, and Asia. For the United States, the size bias was set to +1.001 mm to match the baseline positivity of 17.3% in the American College of Radiology (ACR) Lung Cancer Screening Registry [25]. For Europe, combining three equally weighted strata based on NELSON, UKLS, and the Multicentric Italian Lung Detection (MILD) trial, the size bias was set to +0.395 mm, +1.528 mm, and –0.752 mm to match the baseline positivity of 20.8%, 26.9%, and 14.3%, respectively [26–28]. The Asian cohort combines ever-smokers and never-smokers, because some Asian screening programs also include never-smokers [29]. For ever-smokers, the size bias was set to +0.083 mm to match the baseline positivity of 16.4% in the Korean Lung Cancer Screening Project (K-LUCAS) [30]. No size bias was applied to never-smokers because the nodule model was calibrated to NLST data, which included only ever-smokers (ESM Table S2).

In the United States, the reader assigned spiculated nodules to Lung-RADS category 4X with a probability of 0.308 to match the 0.7% rate of category 4X in the ACR registry. The reader model was then locked. For comparison, two other readers were simulated using the same participants and nodules: an AI-assisted reader, which recovered up to 30% of nodules missed by the human reader depending on nodule size and type, and a perfect-detection reader, which detected every nodule (ESM Table S2). The nodule and reader models were integrated into the participant model to generate cohorts for the three geographical regions.

### Participant model

In the participant model, age, sex, and smoking history were based on published reference populations for each geographical region. In the United States cohort, to reflect clinical screening practice, participants were ever-smokers eligible under the 2013 US Preventive Services Task Force criteria (55 to 80 years, at least 30 pack-years, quit within 15 years). Age, sex, smoking history, and body mass index were based on the ACR registry, and race, ethnicity, and family history of lung cancer were based on the NLST [16, 25, 31]. In the European cohort, age, sex, smoking history, and family history of lung cancer were based on NELSON, UKLS, and MILD [2, 26–28, 32]. In the Asian cohort, 60% of participants were assumed to be ever-smokers and 40% never-smokers. For ever-smokers, age, sex, and smoking eligibility were based on K-LUCAS [30]. For never-smokers, age eligibility and family history of lung cancer were based on the Taiwan Lung Cancer Screening in Never-Smoker Trial (TALENT) [29]. A sensitivity analysis was performed by adjusting the probability of malignancy in never-smokers based on a published Korean cohort [33] (ESM Table S3). In all cohorts, Lung-RADS categories (v2022) resulted from the nodule and reader models. The participant model also simulated incidental CT findings (such as emphysema, coronary artery calcification, and post-tuberculous sequelae) and self-reported lung disease. Their probability depended on participant characteristics and was set to match target prevalences for each geographical region [34] (ESM Table S2).

### Longitudinal ten-year screening and work-up

After baseline (T0), nine annual rounds (T1-T9) were simulated over a continuous ten-year horizon with each routine scan scheduled 12 months after the last attended CT. Every scan was categorized with Lung-RADS v2022 based on nodule type, size, and growth [35]. Category 3 and 4A nodules led to short-interval follow-up CT at 6 and 3 months. Category 4B and 4X nodules measuring 8 mm or more led to diagnostic work-up with PET/CT, percutaneous needle biopsy, or surgical resection. Category 4B and 4X nodules smaller than 8 mm were first followed with CT at 3 months because guidelines recommend CT surveillance for nodules of this size [36, 37]. These nodules were then biopsied only if they still measured at least 6 mm and remained in category 4B or 4X. Immediate work-up of these nodules was tested in a sensitivity analysis (ESM Table S3). Procedural complications, such as pneumothorax after needle biopsy (25.9%), were also simulated [38] (ESM Table S2). Malignant nodules confirmed by work-up were recorded as screen-detected cancers. Completion of the recommended follow-up CT (categories 3 and 4A) or diagnostic work-up (categories 4B and 4X) was based on published data from five North Carolina screening sites. We used the total completion rates for on-time or late follow-up (68.6% for category 3, 77.3% for 4A, and 80.5% for 4B or 4X). These rates were applied in all regions. In a sensitivity analysis, we used the NLST rate (90.4%) for categories 3, 4A, 4B, and 4X [1, 39].

Adherence to annual screening examinations was modeled separately from follow-up after a positive screen. The probability of attending each annual round depended on whether the previous round was attended (two-state Markov model). In the United States, attendance at the first annual round was 22.3% based on the ACR registry [25]. Sensitivity analyses used 61.2% based on five health care systems in the United States and 95% based on the NLST [1, 40]. In subsequent rounds, attendance was 67.0% after an attended round and 24.6% after a missed round [40]. In Europe, attendance at the first annual round and at subsequent rounds after an attended round was 92%, and 70% after a missed round. Overall attendance was about 90%, matching NELSON and a UK screening pilot [2, 41]. In Asia, attendance at the first annual round and at subsequent rounds after an attended round was assumed to be 75%, and 35% after a missed round.

The participant model also simulated smoking cessation, death from other causes, loss of screening eligibility, and lung cancers not visible as a nodule on CT (such as mediastinal, hilar, or bronchial lesions). For all three geographical regions, 12% of current smokers quit smoking each year based on the NLST (ESM Table S2). The annual probability of death from other causes was also based on the NLST and varied with age, smoking, and emphysema. This probability was set to an average of 1.4% in the United States cohort, and the same model was then applied to Europe and Asia [42]. Participants lost eligibility after age 80 in the United States based on the 2013 criteria, 75 in Europe, and 74 (ever-smokers) or 75 (never-smokers) in Asia based on K-LUCAS and TALENT [25, 29, 30]. In the United States and among Asian ever-smokers, eligibility ended 15 years after quitting smoking (ESM Table S2). Lung cancers not visible as a nodule were added as diagnoses outside screening at a rate of 45.6 per 100,000 per year based on NLST interval cancers [43].

### Calibration and evaluation

Calibrated parameters were adjusted by numerical search in separate calibration samples. The locked nodule and reader models were evaluated in independent simulated NLST populations (10 replicates of 26,309 participants). The results were compared with five published NLST values: sensitivity at baseline and after baseline using the NLST criteria, sensitivity at baseline and after baseline using the Lung-RADS criteria, and false-positive rate after baseline using the Lung-RADS criteria [1, 44]. Agreement with the published NLST values was graded using the following predefined criteria: a result was categorized as 1) passed if it was within the published 95% confidence interval, 2) acceptable if it was outside this interval but within ±5.0 percentage points of the published value for sensitivity (88.5-98.5% at baseline and 88.8-98.8% after baseline using the NLST criteria, 79.9-89.9% at baseline and 73.6-83.6% after baseline using the Lung-RADS criteria) or ±25% of the published value for false-positive rate (4.0-6.6%), and 3) failed if it was neither passed nor acceptable.

Cohorts of 10,000 participants per region were then generated with the participant model 50 times using different random seeds (replicate cohorts). The main cohort of each geographical region was the replicate with the number of lung cancer diagnoses over ten years closest to the median of the 50 replicates. Each main cohort is provided as a dataset of three linked files: 1) all participants, 2) nodules documented on routine screens, and 3) all nodules, including those never documented, with their true values such as size and malignancy status. Outputs of the 50 replicates were summarized as the median and 2.5th to 97.5th percentiles (95% simulation range) and compared with published values. The AI-assisted and perfect-detection readers (50 replicates) and 42 sensitivity analyses (10 replicates each) used the same random seeds as the cohorts generated with the human reader to ensure that differences in results reflected the change in reader or model input rather than random variation (ESM Table S3). Lung cancer diagnosis rates per 100,000 program person-years were calculated for all diagnoses over ten years and for diagnoses after the first year (Table 2). Follow-up ended at diagnosis, other-cause death, or ten years. Lung cancers diagnosed outside screening within one year of a negative screen were counted separately as interval cancers.

## Results

### Comparison with the NLST

Based on the predefined criteria for agreement with the published NLST values, two results passed: sensitivity at baseline using the NLST criteria (93.2% versus 93.5% published) and false-positive rate after baseline using the Lung-RADS criteria (5.4% versus 5.3%). Two results were acceptable: sensitivity after baseline using the NLST criteria (89.5% versus 93.8%) and sensitivity at baseline using the Lung-RADS criteria (89.4% versus 84.9%). One result failed: sensitivity after baseline using the Lung-RADS criteria (83.9% versus 78.6%) [1, 44] (ESM Table S4).

### Main cohorts

The three main cohorts (one per geographical region) contained 30,000 participants. Mean age (standard deviation) was 64.9 (6.5) years in the United States cohort, 61.4 (6.1) years in the European cohort, and 62.6 (5.5) years in the Asian cohort. The proportion of men was 51.6% in the United States cohort (matching the ACR registry), 76.1% in the European cohort (matching the average of NELSON, UKLS, and MILD), and 70.3% in the Asian cohort (based on K-LUCAS for ever-smokers) [2, 25–28, 30, 32] (Table 1).

**Table 1.**
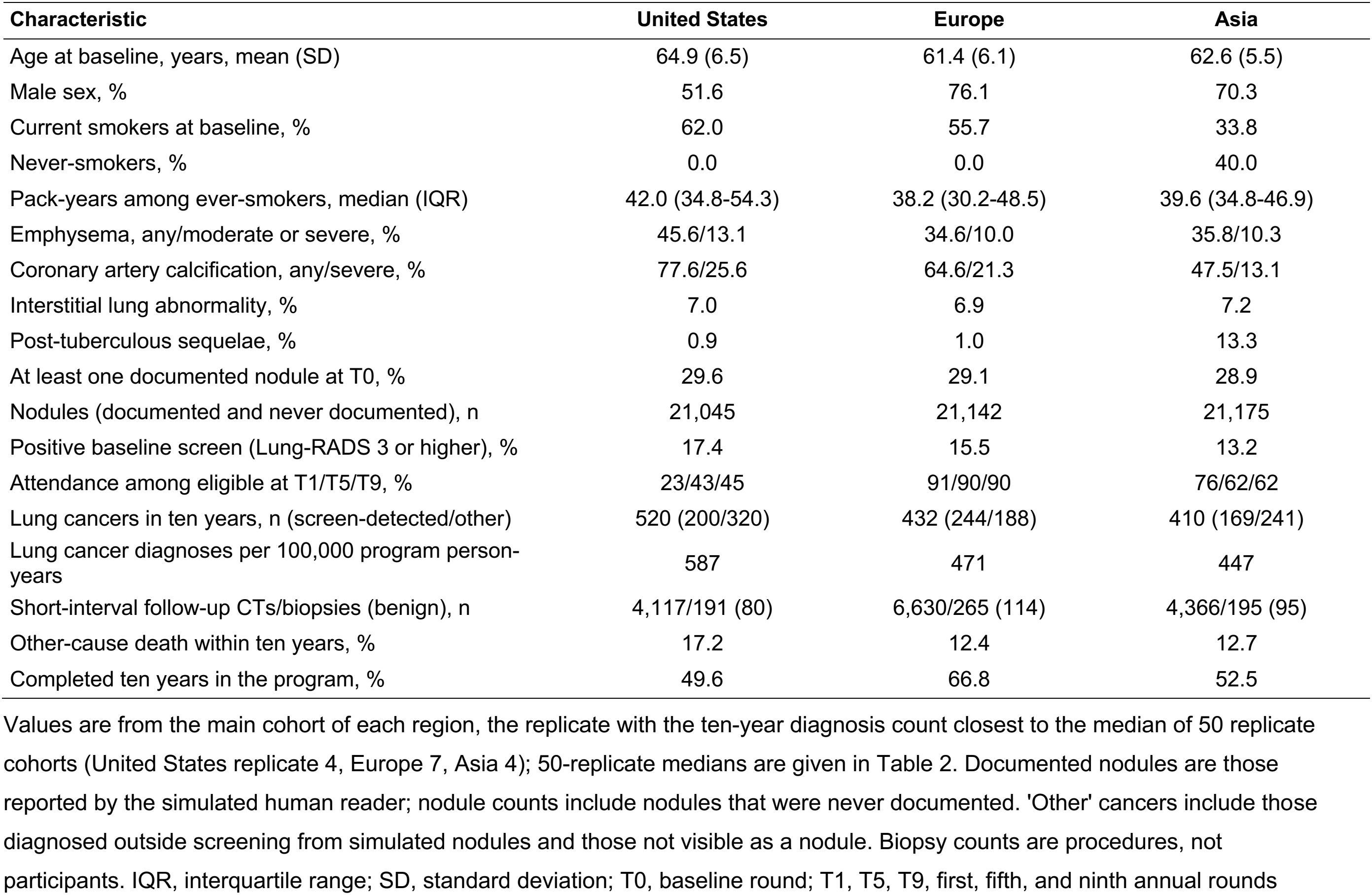
Baseline characteristics and ten-year outcomes of the simulated cohorts (main cohorts, 10,000 participants per region)

| **Characteristic** | **United States** | **Europe** | **Asia** |
|---|---|---|---|
| Age at baseline, years, mean (SD) | 64.9 (6.5) | 61.4 (6.1) | 62.6 (5.5) |
| Male sex, % | 51.6 | 76.1 | 70.3 |
| Current smokers at baseline, % | 62.0 | 55.7 | 33.8 |
| Never-smokers, % | 0.0 | 0.0 | 40.0 |
| Pack-years among ever-smokers, median (IQR) | 42.0 (34.8-54.3) | 38.2 (30.2-48.5) | 39.6 (34.8-46.9) |
| Emphysema, any/moderate or severe, % | 45.6/13.1 | 34.6/10.0 | 35.8/10.3 |
| Coronary artery calcification, any/severe, % | 77.6/25.6 | 64.6/21.3 | 47.5/13.1 |
| Interstitial lung abnormality, % | 7.0 | 6.9 | 7.2 |
| Post-tuberculous sequelae, % | 0.9 | 1.0 | 13.3 |
| At least one documented nodule at T0, % | 29.6 | 29.1 | 28.9 |
| Nodules (documented and never documented), n | 21,045 | 21,142 | 21,175 |
| Positive baseline screen (Lung-RADS 3 or higher), % | 17.4 | 15.5 | 13.2 |
| Attendance among eligible at T1/T5/T9, % | 23/43/45 | 91/90/90 | 76/62/62 |
| Lung cancers in ten years, n (screen-detected/other) | 520 (200/320) | 432 (244/188) | 410 (169/241) |
| Lung cancer diagnoses per 100,000 program person-years | 587 | 471 | 447 |
| Short-interval follow-up CTs/biopsies (benign), n | 4,117/191 (80) | 6,630/265 (114) | 4,366/195 (95) |
| Other-cause death within ten years, % | 17.2 | 12.4 | 12.7 |
| Completed ten years in the program, % | 49.6 | 66.8 | 52.5 |

Values are from the main cohort of each region, the replicate with the ten-year diagnosis count closest to the median of 50 replicate cohorts (United States replicate 4, Europe 7, Asia 4); 50-replicate medians are given in Table 2. Documented nodules are those reported by the simulated human reader; nodule counts include nodules that were never documented. 'Other' cancers include those diagnosed outside screening from simulated nodules and those not visible as a nodule. Biopsy counts are procedures, not participants. IQR, interquartile range; SD, standard deviation; T0, baseline round; T1, T5, T9, first, fifth, and ninth annual rounds

The main cohorts contained 63,362 nodules. Of these nodules, 22,799 were documented by the simulated human reader at least once (22,479 on routine screens and 320 on short-interval follow-up CTs only) and 40,563 were never documented (Table 1). For solid nodules in the three cohorts combined, the proportion of malignant nodules was 37.5% (365/973) with a measured VDT of ≤400 days, 6.8% (17/250) with >400-600 days, and 1.5% (7/457) with >600 days.

Per 1,000 enrolled participants over ten years, the United States cohort generated 3,526 routine low-dose CT examinations, 412 short-interval follow-up CTs, 94 PET/CTs, and 19.1 biopsies, leading to 20.0 screen-detected cancers. The European cohort generated 7,718 examinations, 663 short-interval follow-up CTs, 163 PET/CTs, and 26.5 biopsies, leading to 24.4 screen-detected cancers. The Asian cohort generated 5,280 examinations, 437 short-interval follow-up CTs, 113 PET/CTs, and 19.5 biopsies, leading to 16.9 screen-detected cancers.

Screening detected 200 of 520 lung cancers (38%) in the United States, 244 of 432 (56%) in Europe, and 169 of 410 (41%) in Asia (Table 1). In the three cohorts combined, 749 lung cancers were diagnosed outside screening (645 from simulated nodules and 104 not visible as a nodule). Of these 749 cancers, 163 were diagnosed within one year of a negative screen (interval cancers).

### Replicate cohorts

The median values and 95% simulation ranges of the 50 replicates for screening positivity, attendance, lung cancers, and biopsies are provided in Table 2. The corresponding values for nodules, routine CT examinations, diagnostic procedures, complications, lung cancers diagnosed outside screening, and interval cancers are provided in ESM Table S5. The results of the AI-assisted and perfect-detection readers and of the main sensitivity analyses are provided in ESM Table S3.

**Table 2.**
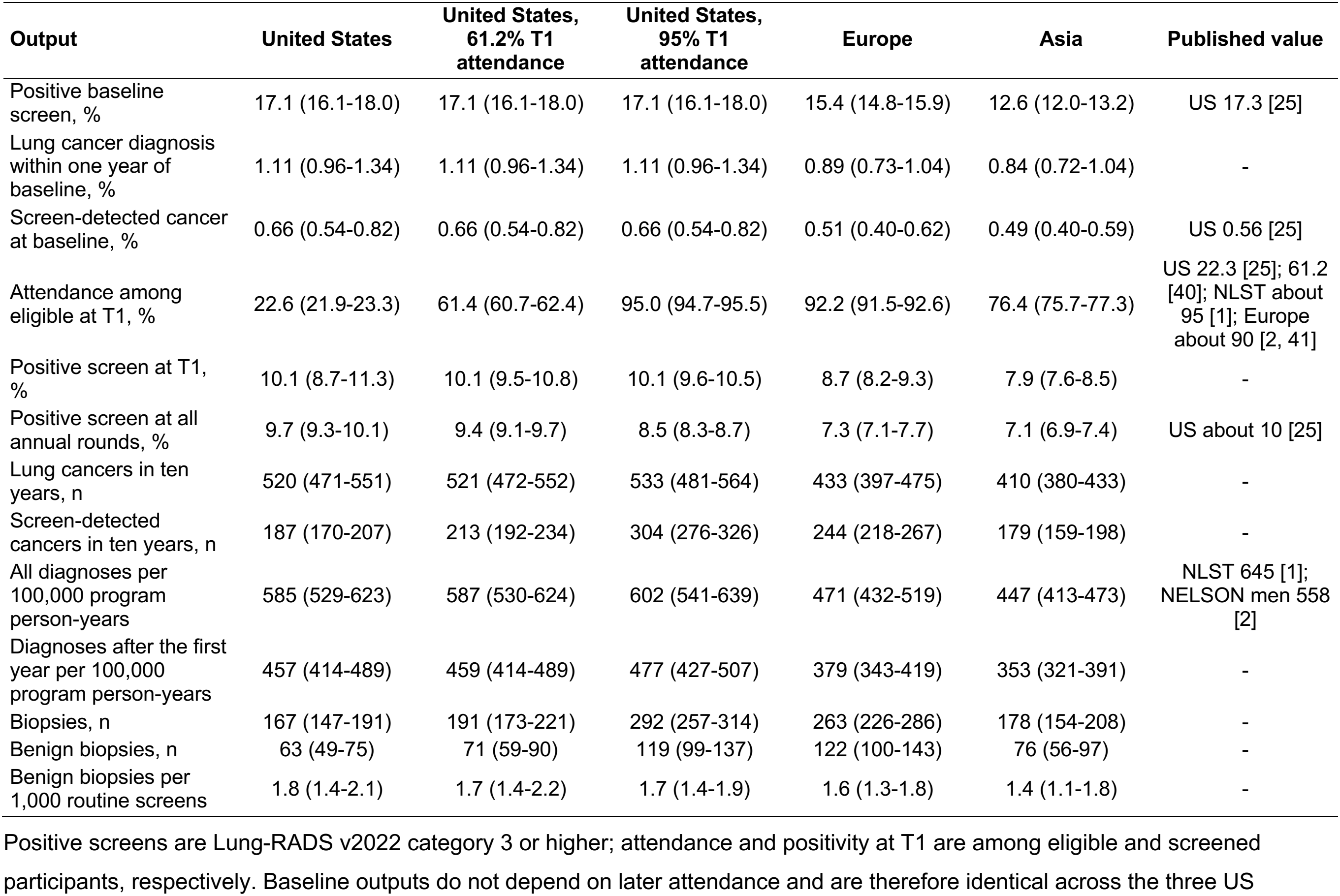
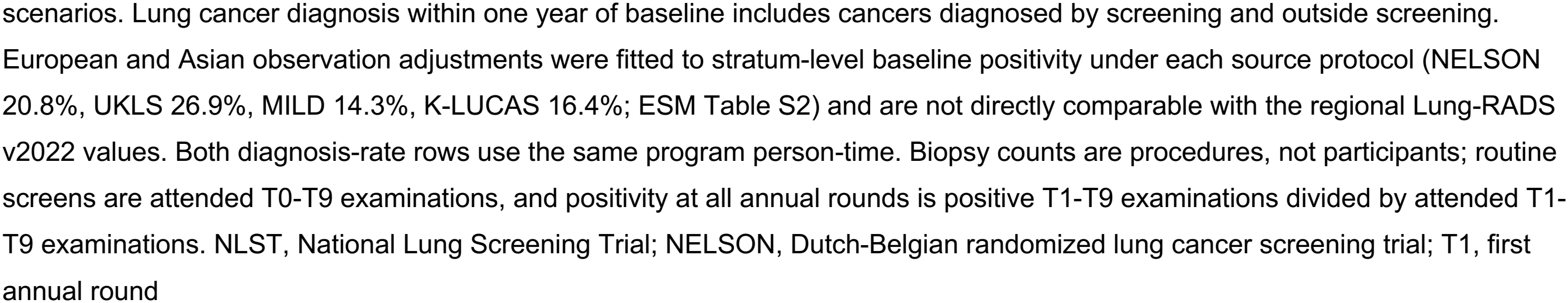
Comparison with published values: median (95% simulation range) across 50 replicate cohorts per region.

## Discussion

Screen-Sim 1.0.0 provides participant- and nodule-level low-dose CT screening cohorts for three regions from a single nodule model calibrated in the NLST and applied without recalibration. It applies Lung-RADS v2022 longitudinally over ten years and keeps true and measured nodule size separate. The true malignancy status of each nodule is also known, which identifies cancers that were still undetected when participants left the program. Alternative nodule management strategies can be explored by rerunning the simulation with different rules. All parameters can be edited and updated as new published data become available.

Screen-Sim generates no CT images. The datasets of the main cohorts contain simulated CT findings and may support operational planning and coordination before a lung cancer screening program is implemented, such as testing data systems and estimating follow-up CT and work-up volumes under different assumptions. Screen-Sim may also help plan lung cancer screening studies. The numbers of lung cancers, follow-up CTs, and biopsies can be estimated for different attendance rates, readers, and nodule management strategies.

This work has limitations. First, the simulation results were compared with published aggregate data and not with participant-level data. Compared with the NLST, the model overestimated interval cancers (10.4 versus 7.7 per 10,000 negative screens) and cancers linked to new solid nodules (9.3% versus 5.7%). It underestimated cancer detection at the second annual round (0.61% versus 0.88%) (ESM Table S4). The lung cancer diagnosis rate in the United States cohorts was also lower than in the NLST, even with 95% attendance (602 versus 645 per 100,000 person-years) [1] (Table 2). Second, the nodule model was calibrated only to published aggregate data from the NLST in the United States. The same model was used for all three regions, assuming similar nodule biology. However, it may be less accurate for Europe and Asia.

Lung cancer diagnosis rates were lower than published in the UKLS stratum (0.99% versus 2.11% within one year), in men in the NELSON stratum (4.54 versus 5.58 per 1,000 person-years over ten years), and in Asian never-smokers compared with TALENT (0.68% versus 2.65% within one year) [2, 26, 29]. The difference with UKLS may be partly explained by its recruitment of participants at high risk of lung cancer. The nodule model was also not calibrated in never-smokers as the NLST included only ever-smokers. Third, follow-up adherence for all three regions was based on a single study from North Carolina, which may not reflect actual adherence in other regions [39]. However, follow-up adherence can be customized in the model, and increasing it to 90.4% had little effect on lung cancer diagnosis rates (ESM Table S3). Fourth, biopsy counts were not calibrated to published data and depended strongly on measurement error and on the management of small nodules (ESM Table S3). Category 4B and 4X nodules smaller than 8 mm were first followed with CT at 3 months based on clinical guidelines, whereas Lung-RADS does not include this recommendation [36, 37]. Fifth, cancer stage, histology, treatment, overdiagnosis, and lung cancer mortality were not modeled, malignant growth was assumed to be exponential, and category 4X was assigned from spiculation alone. Finally, 14 of the 73 main model inputs were low-confidence assumptions, including annual screening attendance in Asia and the proportions of ever-smokers (60%) and never-smokers (40%) in the Asian cohort. Uncertainty in the model inputs is not included in the 95% simulation ranges, which reflect only random variation. Although the model inputs were based on published data when available, results obtained with the simulated data, such as screening performance, risk factors, or the performance of predictive models, depend on these inputs and may not generalize to clinical practice.

In conclusion, Screen-Sim 1.0.0 generates transparent, reproducible, and adjustable simulated screening cohorts with nodule-level ground truth for the United States, Europe, and Asia. It is intended as a planning and methodological resource for use before real data are available, not as a substitute.

## Declarations

### Ethics approval and consent to participate

Not applicable. The study used only simulated data. No human participants or human data were involved.

### Availability of data and materials

The simulated main cohorts, the results of all sensitivity analyses, and the data dictionary for Screen-Sim version 1.0.0 are openly available in Zenodo (https://doi.org/10.5281/zenodo.25705298). The data are released under the Creative Commons Attribution 4.0 International License (CC BY 4.0). The source code is available from the authors on reasonable request.

### Authors’ contributions

Bilal El Kaddouri: Conceptualization, Methodology, Software, Formal analysis, Writing – original draft. Pierre Alain Gevenois: Validation, Supervision, Writing – review & editing. Alexander A.

Bankier: Conceptualization, Methodology, Validation, Supervision, Writing – original draft, Writing – review & editing.

### Use of artificial intelligence

The authors used large language models (Claude, Anthropic; OpenAI Codex; Google Antigravity) to assist with literature searches, parameter extraction, software implementation, code review, figure preparation, and drafting and editing of the manuscript and supplement. The authors reviewed all outputs and are fully responsible for the accuracy and interpretation of the work. BEK thanks Google for providing access to Google Antigravity through its program for scientists.

## Supporting information

Electronic Supplementary Material

## Data Availability

The simulated main cohorts, the results of all sensitivity analyses, and the data dictionary for Screen-Sim version 1.0.0 are openly available in Zenodo (https://doi.org/10.5281/zenodo.25705298). The data are released under the Creative Commons Attribution 4.0 International License (CC BY 4.0). The source code will be made publicly available upon acceptance of the article in a peer-reviewed journal and is currently available from the authors on reasonable request.

## Abbreviations

ACR: American College of Radiology
AI: Artificial intelligence
CISNET: Cancer Intervention and Surveillance Modeling Network
CT: Computed tomography
ESM: Electronic Supplementary Material
K-LUCAS: Korean Lung Cancer Screening Project
Lung-RADS: Lung CT Screening Reporting and Data System
MILD: Multicentric Italian Lung Detection trial
NELSON: Dutch-Belgian randomized lung cancer screening trial (Nederlands-Leuvens Longkanker Screenings Onderzoek)
NLST: National Lung Screening Trial
PET/CT: Positron emission tomography/computed tomography
TALENT: Taiwan Lung Cancer Screening in Never-Smoker Trial
UKLS: UK Lung Cancer Screening trial
VDT: Volume-doubling time

