## Supplementary material for "Screen-Sim: A Simulation of Ten-Year CT Lung Cancer Screening Cohorts with Nodule-Level Data": Electronic Supplementary Material

**ESM Table S1.** Related simulation resources

| Feature | Screen-Sim | CISNET lung models | Synthea | Virtual Lung Screening Trial |
| --- | --- | --- | --- | --- |
| Primary use | Test longitudinal screening data systems | Compare screening policies | Generate synthetic health records | Simulate imaging and detection |
| Relevant output | Linked participant and nodule records, diagnostic work-up, and reader profiles | Population outcomes derived from disease histories | Patient records in standard formats | Simulated images and reader results |
| Nodule information | Measured size and volume, annual categories, true nodule histories | Tumor natural history varies by model | General clinical records | Lesions inserted in phantoms |
| Context | Three illustrative scenarios | Primarily US policy analyses | Configurable synthetic populations | NLST-inspired design |
| Access in this comparison | Simulated datasets | Published model reports | Synthetic records and software | Published imaging study |

CISNET lung models, Synthea, and VLST are described in the cited publications.[1-3]

**ESM Table S2.** Input parameters and sources

| Region | Domain | Parameter | Value used | ESM reference | Confidence | Note |
| --- | --- | --- | --- | --- | --- | --- |
| US | Demographics | Age distribution 55-59/60-64/65-69/70-74/75-80 y | 22.1/25.9/17.9/18.2/6.5% | [4] | High | ACR Lung Cancer Screening Registry |
| US | Demographics | Male sex | 51.7% | [4] | High | - |
| US | Smoking | Current versus former smokers | 61.4%/38.6% | [4] | High | - |
| US | Smoking | Pack-years | minimum 30; mean 47.3, SD 17.9 (shifted gamma) | [5] | High | ACR registry distribution (median 41); 2021 USPSTF 20 pack-year threshold not modeled |
| US | Demographics | BMI | Normal (28.1, 5.8) $kg/m^2$ | [5] | Moderate | Fitted to ACR registry BMI categories |
| US | Demographics | Race/ethnicity | White 90.0, Black 4.4, Hispanic 1.8, Asian 2.1, Other 1.7% | [6] | Moderate | NLST; under-represents minorities relative to current US practice |
| US | Risk | Family history of lung cancer | 20.7% | [6] | High | - |
| US | Adherence | Attendance at T1, then after attendance/absence | 0.223 (ACR registry primary; 0.612 sensitivity), then 0.670/0.246 | [4, 7] | Moderate | Silvestri 2023 22.3% 11-15-month annual return primary; Kim 2025 61.2% health-system adherence as sensitivity; T2+ transitions extrapolated |
| US | Eligibility | Upper age; maximum years since quitting | 80 y; 15 y | [4] | Moderate | Historical 2013 USPSTF eligibility scenario |

| Region | Domain | Parameter | Value used | ESM reference | Confidence | Note |
| --- | --- | --- | --- | --- | --- | --- |
| US | Calibration | Baseline positive screen (Lung-RADS ≥3) and 4X share | 17.3% overall; 0.7% 4X (reader size bias +1.001 mm at 5 mm; 4X spiculation scaling 0.308) | [4, 5] | High | Population-specific reader size bias added to the locked nodule model. In all fitted populations, size bias is largest at 5 mm and zero at 3 and 7 mm (modeling assumption), because the ACR registry and the NLST differed mainly in category 3 (10.2% versus 6.4%) [5] |
| US | Calibration | Nodule model: baseline size and malignancy (NLST) | Church 2013 five size bins; Tailor 2025 Lung-RADS 1.1 categories; Church 2013 baseline-year cancers | [5, 8, 9] | High | Single nodule model calibrated to the NLST, locked, and applied to all regions without recalibration |
| US | Nodules | Baseline nodule presence, including undetected nodules (US ACR/NLST) | 60% (nodule-presence intercept 0.2782 in NLST, 0.2147 in ACR); ~28.8% documented ≥3 mm | [4, 8] | Moderate | The intercept was recentered to retain 60% nodule prevalence under ACR registry covariates and was not fitted to positivity or cancers. Under human-reader detection, 60% nodule prevalence yields ~26.5% documented ≥4 mm in NLST and ~28.8% ≥3 mm in US ACR |
| US | CT finding | Emphysema (any) | 45.3% | [10] | Moderate | International pooled estimate |
| US | CT finding | Coronary calcification any; mild/moderate/severe | 77.7%; 28.0/24.1/25.6% of all | [11] | High | Massachusetts screening cohort |
| EU | Demographics | Three equal strata: NELSON/UKLS/MILD type; age | 58.5±5/67.1±4.1/58.5±5 y | [12-14] | Moderate | Age bounds 50-75, 50-75, and 49-75. SDs for NELSON and MILD assumed |
| EU | Demographics | Male sex NELSON/UKLS/MILD | 83.3/75.4/68.4% | [12-14] | High | - |

| Region | Domain | Parameter | Value used | ESM reference | Confidence | Note |
| --- | --- | --- | --- | --- | --- | --- |
| EU | Smoking | Current smokers NELSON/UKLS/MILD | 56.0/38.3/68.6% | [12-14] | High | - |
| EU | Smoking | Pack-years (median) | 38/38/39 (lognormal, sigma 0.35) | [12, 14] | Moderate | Assumed spread and UKLS median. Lower bounds 15, 15, and 20 pack-years |
| EU | Risk | Family history of lung cancer | 25% | [13] | Moderate | Applied to all EU strata |
| EU | Demographics | BMI; ethnicity | Normal (26.8, 4.3); White 95% | - | Low (assumption) | Not verified |
| EU | CT finding | Emphysema; coronary calcification | 33.4%; 64.2% | [15] | Moderate | SUMMIT prevalence, US severity split |
| EU | Calibration | Reader size bias, fitted only to baseline positivity (largest at 5 mm) | NELSON +0.395 mm (20.8% target), UKLS +1.528 mm (26.9%), MILD -0.752 mm (14.3%); 4X spiculation scaling 0 in Europe and Asia (primary), because no published 4X rate was available to match | [13, 14, 16, 17] | Moderate | Locked NLST nodule-presence intercept (0.2782) applied; positivity defined as in each source trial; cancer detection not used for fitting |
| EU | Adherence | Attendance after attendance/absence | 0.92/0.70 | [12, 18] | Moderate | Gives ~90% at each visit, as in NELSON and the second Manchester screen |
| EU | Eligibility | Upper age | 75 y | - | Low (assumption) | Trial-type upper limit |
| Asia | Design | Ever-smoker/never-smoker program mix | 60%/40% (100/0 and 80/20 sensitivities) | - | Low (assumption) | Synthetic design weights: Korea smoker-based plus Taiwan/China never-smoker programs; strata reported separately |
| Asia | Demographics | Ever-smoker stratum: age; male | Normal (62.5, 6.7), 55-74 y, 97.4% male | [19, 20] | Moderate | SD estimated from IQR 58-67 |

| Region | Domain | Parameter | Value used | ESM reference | Confidence | Note |
|---|---|---|---|---|---|---|
| Asia | Smoking | Ever-smoker stratum: current share; pack-years | 55%; min 30, mean 42, SD 10 | [19] | Low (assumption) | Only eligibility threshold sourced |
| Asia | Demographics | Never-smoker stratum: age; male | Normal (62, 5.5), 55-75 y; 30% | [21] | Low (assumption) | Age range from TALENT eligibility |
| Asia | Risk | Family history never/ever stratum | 50%/15% | [21] | Moderate | TALENT 6,009/12,011; ever-smoker value assumed |
| Asia | CT finding | Emphysema ever/never | 45.3%/19.9% | [10, 22] | Moderate | Never-smoker value from mixed-smoking Chinese cohort (Nie 2025) |
| Asia | CT finding | Coronary calcification ever/never | 64.2%/20.4% (grades 86.3/11.4/2.3%) | [15, 23] | Moderate | Ever-smoker value borrowed from SUMMIT; never-smoker value from mixed-smoking Chinese cohort (Zhang 2022) |
| Asia | CT finding | Airway wall thickening | 35.7% | [22] | Moderate | Mixed-smoking Chinese cohort applied to both Asian strata |
| Asia | CT finding | Post-tuberculous sequelae | 13% | [19] | Moderate | K-LUCAS value applied to both strata |
| Asia | Nodules | Nodule type, never-smoker stratum | Solid 64.6/non-solid 30.0/part-solid 5.4% (45/45/10 sensitivity) | [24] | Moderate | Nodules >4 mm in mixed-smoking Anhui cohort applied to never-smoker stratum |
| Asia | Calibration | Reader size bias in ever-smokers; never-smokers exploratory | Ever-smoker stratum +0.083 mm (K-LUCAS Lung-RADS v1.0 16.4%, 1,868/11,394); never-smoker stratum unfitted (bias 0, malignancy risk multiplier 1.0 primary, 0.52 Kang sensitivity) | [19, 21, 25] | Moderate | Locked nodule model and NLST nodule-presence intercept applied; never-smoker stratum exploratory and unfitted, because the NLST included only ever-smokers (below TALENT one-year diagnoses of 2.65%) |
| Asia | Adherence | Attendance after attendance/absence | 0.75/0.35 | - | Low (assumption) | No verified Asian annual figure; Korean national program is biennial |

| Region | Domain | Parameter | Value used | ESM reference | Confidence | Note |
| --- | --- | --- | --- | --- | --- | --- |
| Asia | Eligibility | Upper age; max years since quitting | 74 y (ever)/75 y (never); 15 y (ever) | [19, 21] | Moderate | - |
| US/EU | CT finding | Airway wall thickening | 13.2% | [26] | Moderate | Controls in an NLST case-control analysis |
| All | CT finding | Interstitial lung abnormality (ILA) | 7% | [27] | High | Pooled screening estimate |
| All | CT finding | ILA subtype: non-subpleural/subpleural non-fibrotic/subpleural fibrotic | 21/40/39% | [28, 29] | Low (assumption) | Fibrotic share from NLST site (fibrotic + mixed 39%); split of non-fibrotic assumed |
| All | CT finding | Respiratory bronchiolitis (ever-smokers/never) | 15.7%/2% | [30] | Moderate | MILD; never-smoker value assumed |
| All | CT finding | Bronchiectasis | 9.2% | [22] | Moderate | Chinese cohort applied to all regions |
| All | CT finding | Pleural plaques | 1.5% (smoker strata)/0.5% (never) | [31] | Moderate | MILD men 2%; female and never-smoker values assumed |
| US/EU | CT finding | Post-tuberculous sequelae | 1% | - | Low (assumption) | No source located |
| All | History | Self-reported COPD/emphysema | 10.6% (3% never-smoker stratum) | [32] | Moderate | Never-smoker rate assumed. Conditional association with emphysema approximated |
| All | History | Chronic bronchitis | 6.7% (3% never-smokers) | [32] | Moderate | Approximation by subtraction. Overlap allowed. Never-smoker rate assumed |
| All | History | Adult asthma; pneumonia ever; tuberculosis; asbestosis | 6.2%; 22.2%; 1.1% (Asia 5%); 1.0% (0.2% never) | [33] | Moderate | Asian TB and never-smoker asbestosis assumed |

| Region | Domain | Parameter | Value used | ESM reference | Confidence | Note |
| --- | --- | --- | --- | --- | --- | --- |
| All | Nodules | Nodule count 1/2/3/4/>4 | 51.5/23.6/10.4/5.6/8.9% | [34] | Moderate | NELSON. For >4, uniform over 5-10 assumed |
| US/EU/Asia-ever | Nodules | Nodule type solid/non-solid/part-solid | 79.7/16.0/4.3% | [35] | Moderate | PanCan relative weights 78.9/15.8/4.3 normalized to sum to one |
| All | Nodules | Perifissural among solid nodules | 1.27% | [35] | Moderate | Approximation to 1% overall in PanCan. Treated as solid for risk generation |
| All | Nodules | Lobe RUL/LUL/RML/RLL/LLL | 32.6/23.1/9.9/18.2/16.2% | [35] | High | PanCan development cohort |
| All | Nodules | Baseline mean diameter distribution (locked NLST fit) | Mixture lognormal (median 3.32 mm, sigma 1.00, tail weight 0.74, tail median 3.73 mm; non-solid size factor 0.804) | [5, 8] | Moderate | Jointly fitted to Church 2013 NLST bins and Tailor 2025 retrospective Lung-RADS 1.1 cells under human reader |
| All | Nodules | Spiculation of solid and part-solid nodules, by true diameter | logit p = -1.92 + 2.18 ln(d/10 mm) | [35] | Moderate | Derived from PanCan; category 4X assigned from spiculation scaled by a setting-specific probability |
| All | Malignancy | Brock full model 2b (primary) and Mayo (locked, sensitivity analysis) | Brock base shift -0.404, new +0.423; Mayo base -1.698, new +0.423 | [8, 35, 36] | Moderate | Fitted through NLST screening engine; Mayo longitudinally miscalibrated (sensitivity only) |
| All | Malignancy | Smoking effect on malignancy assignment, ever-smokers (log-odds) | PLCOm2012 smoking variables (smoking status, cigarettes per day, years smoked, and years since quitting) with published coefficients; female sex removed from the Brock model in ever-smokers | [37, 38] | Moderate | Not validated jointly; disabled in never-smokers. Years smoked and cigarettes per day were derived from age, pack-years, and years since quitting |

| Region | Domain | Parameter | Value used | ESM reference | Confidence | Note |
|---|---|---|---|---|---|---|
| All | Malignancy | Malignant nodules present at baseline but too small to be detected | rate 0.00792/person × exp(smoking offset), size median 1.5 mm (0.5-3.0 mm) | [9, 39] | Low (assumption) | Fitted jointly with new-nodule onset to NLST T1/T2 cancer rates; fixed sub-3 mm size with 1.0/2.0 mm and rate=0 sensitivities |
| All | Reader | Human reader detection (main), AI-assisted scenario, perfect-detection comparator | Size- and type-dependent detection curves; between-read correlation 0.50; recovery of previously documented nodules 0.90; prior-image review odds ratio 4.0; double-reading recovery 0.10 (NELSON/UKLS); AI recovery of missed nodules 0.30 (rising from 0 at 4 mm to 0.30 at 5 mm for solid nodules, and from 0 at 5 mm to 0.30 at 6 mm for subsolid nodules) | [40-43] | Moderate | Human reader primary for all calibration and main cohorts; detection below 4 mm is assumed; AI assistance models recent deep-learning detection; perfect-detection retains human measurement error |
| All | Follow-up | New nodules per year (locked NLST fit) | 7.49% per year (85% one, 15% two); median 2.59 mm (sigma 0.90) | [39, 44] | Moderate | Fitted to Pinsky 2017 NLST new solid nodule rate (2.6% ≥4 mm), size split, and cancer linkage |
| All | Outcome | Lung cancers not visible as a nodule on CT | 26/56,980 per year (45.6/100k; 0 and 20/56,980 sensitivities) | [9, 45] | Low (assumption) | Informed by Gierada 2017 NLST non-nodular or occult interval cases (26 of 44) |
| All | Follow-up | Resolution of benign nodules | 10% baseline solid by year 1; 55% new solid <500 $mm^3$; 67% new subsolid | [46-48] | Moderate | Piecewise timing (77.3% by 3 months for baseline). Applying the observed resolution fraction for new subsolid nodules (33/49 with follow-up) to benign subsolid nodules is a model assumption |
| All | Nodules | Part-solid solid-component fraction | Uniform (20%, 80%) of mean diameter at origin; 30% at non-solid conversion | - | Low (assumption) | Initial solid-component diameter and conversion ratio; uncalibrated assumption |

| Region | Domain | Parameter | Value used | ESM reference | Confidence | Note |
| --- | --- | --- | --- | --- | --- | --- |
| All | Growth | Non-solid to part-solid conversion rate (malignant) | 9.3% per year | [49] | Moderate | Derived from the published five-year rates of growth and of new solid components in pure ground-glass nodules (Kakinuma 2016) |
| All | Growth | Malignant volume-doubling time, mean: solid/part-solid/non-solid | 207/536/669 days (lognormal, sigma 0.6, mean matched) | [50] | Moderate | Systematic review of 33 studies; exponential growth capped at 60 mm |
| All | Growth | Benign nodules that grow (solid and part-solid) | 7%; median VDT 389 days for 1-2 years (capped at 30 mm) | [51, 52] | Moderate | Benign non-solid nodules do not grow |
| All | Measurement | Mean diameter and volume measurement error (intra-reader base case) | SD 0.5 mm solid, 0.9 mm spiculated, 0.5 mm subsolid, 0.4 mm solid component; volume SD 8.6% (independent) | [53-57] | Moderate | Inter-reader (0.7/1.3/0.8/1.3 mm) and minimal-error (0.05 mm + 3%) sensitivities; reader size bias applies to diameter only in the base case and exported volumes are unadjusted; VDT categories from NELSON (Horeweg 2014) |
| All | Follow-up | Hazard of diagnosis outside screening because of symptoms | $h(d) = 1.238 \times (d/30 \text{ mm})^3$ per year (continuous-time competing hazard) | - | Low (assumption) | Calibrated to 30 mm median presentation diameter in malignant solid nodules; reference diameter 20/40 mm and exponent 2/4 as sensitivities |

| Region | Domain | Parameter | Value used | ESM reference | Confidence | Note |
| --- | --- | --- | --- | --- | --- | --- |
| All | Classification | Lung-RADS v2022 management | Baseline, 6-month (category 3), 3-month (category 4A), and work-up (category 4B/4X) pathways | [58, 59] | High | Growth >1.5 mm within 12 months (longer intervals annualized); slow growth in solid or part-solid nodules (diameter increasing across at least three consecutive examinations, >1.5 mm in total, with no individual step meeting the growth criterion) assigned category 4B (model interpretation of note 8); size-category crossing; documentation ≥3 mm (modeling assumption); prior-image review |
| All | Management | Small (<8 mm) category 4B/4X CT-first reassessment | 3-month diagnostic CT; biopsy if ≥6 mm persists at second due exam; stepped 4B/4X→3→2 de-escalation | [59-61] | Low (assumption) | Multidisciplinary-practice assumption for <8 mm category 4B/4X nodules; immediate work-up, three-exam confirmation, and solid-component gate tested in sensitivities |
| All | Management | Recommended follow-up adherence (primary and trial sensitivity) | Rivera 2022 (on-time/extended completion: category 3, 30.0%/68.6%; category 4A, 49.5%/77.3%; category 4B or 4X, 68.0%/80.5%); NLST 90.4% sensitivity | [9, 62] | Moderate | Primary analysis applied completion rates from five North Carolina screening sites (n = 685) across all three regions; NLST 90.4% as high-adherence sensitivity |
| All | Management | Diagnostic work-up and complication rates | PET sensitivity/specificity 82%/92%; biopsy sensitivity 92.1%, nondiagnostic results 6.8%, pneumothorax 25.9%, drain 6.9%; benign surgery complication 15.9% (major 5.5%) | [9, 63-66] | Moderate | Harms strongly sensitive to uncalibrated measurement error (three- to fourfold from minimal to inter-reader error) and small-4B/4X management; not calibrated to clinical biopsy yield |

| Region | Domain | Parameter | Value used | ESM reference | Confidence | Note |
| --- | --- | --- | --- | --- | --- | --- |
| All | Smoking | Smoking initiation age | 18 y | - | Low (assumption) | Used to derive years smoked and cigarettes per day from age, pack-years, and years since quitting |
| All | Smoking | Annual quit probability (current smokers) | 12% | [67] | Moderate | NLST/ACRIN annual point abstinence modeled as permanent cessation |
| All | Mortality | Annual other-cause death (US calibration target) | 1.4% (log-odds modifiers: age +0.09, current +0.47, moderate or severe emphysema +0.40) | [32] | Moderate | Derived from NLST; same hazard model applied to all regions |

Of 73 inputs, 13 were directly reported (High), 46 were adapted from published studies (Moderate), and 14 were assumptions (Low). References for assumptions indicate their rationale. Reference numbers refer to the ESM bibliography. AI, artificial intelligence. BMI, body mass index. ILA, interstitial lung abnormality. PET, positron emission tomography. SD, standard deviation. VDT, volume-doubling time.

**ESM Table S3.** Sensitivity and reader-profile analyses

Medians in US/Europe/Asia order for cohorts of 10,000. Replicates were paired using the same random seeds within each panel. Dashes indicate scenarios that did not apply. Fifteen of the 42 sensitivity analyses are shown; the results of all 42 are available in Zenodo (see main article). The base row uses the first ten primary replicates, so medians can differ from the 50-replicate values in Table 2.

*A. Sensitivity analyses, 10 replicates*

| Scenario | Positive T0, % | Positive T1-T9, % | Incidence per 100,000 PY | Benign biopsies, n | Benign biopsies per 1,000 routine screens |
| --- | --- | --- | --- | --- | --- |
| Base case (intra-reader error, CT-first <8 mm 4B/4X) | 17.0/15.4/12.7 | 9.8/7.3/7.3 | 573/484/450 | 63/124/84 | 1.8/1.6/1.6 |
| Immediate work-up for <8 mm 4B/4X | 17.0/15.4/12.7 | 9.9/7.5/7.4 | 576/485/451 | 270/605/353 | 7.6/7.8/6.6 |
| Three-exam confirmation for <8 mm 4B/4X | 17.0/15.4/12.7 | 9.8/7.3/7.3 | 572/485/450 | 47/106/67 | 1.3/1.4/1.3 |
| Solid-component <8 mm gate for 4B/4X | 17.0/15.4/12.7 | 9.8/7.3/7.3 | 572/482/449 | 56/107/73 | 1.6/1.4/1.4 |
| Slow-growth rule off | 17.0/15.4/12.7 | 9.3/6.8/6.7 | 570/481/448 | 36/68/48 | 1.0/0.9/0.9 |
| Inter-reader error | 16.8/15.3/12.8 | 12.5/10.7/10.0 | 576/485/452 | 145/326/187 | 4.1/4.3/3.5 |
| Minimal error | 17.5/15.4/12.4 | 7.0/4.6/5.0 | 574/484/451 | 45/79/59 | 1.3/1.0/1.1 |
| Trial-level follow-up adherence (90.4%) | 17.0/15.4/12.7 | 9.6/7.0/7.0 | 576/482/454 | 67/124/91 | 1.9/1.6/1.7 |
| Mayo malignancy comparator[36] | 17.0/-/- | 10.4/-/- | 967/-/- | 59/-/- | 1.7/-/- |
| Asian never-smoker risk multiplier 0.52[25] | -/-/12.7 | -/-/7.3 | -/-/382 | -/-/87 | -/-/1.6 |
| Asia, ever-smokers only | -/-/13.4 | -/-/7.9 | -/-/490 | -/-/83 | -/-/1.7 |
| Asia, ever-smokers/never-smokers 80:20 | -/-/13.3 | -/-/7.5 | -/-/468 | -/-/82 | -/-/1.6 |
| Europe and Asia, 4X spiculation scaling 0.308 | -/15.4/12.7 | -/7.3/7.3 | -/484/450 | -/132/87 | -/1.7/1.6 |
| Regional bias recentered | -/15.7/12.7 | -/7.1/7.3 | -/484/448 | -/128/82 | -/1.7/1.5 |
| Without lung cancers not visible as a nodule | 17.0/15.4/12.7 | 9.8/7.3/7.3 | 533/445/420 | 64/126/84 | 1.8/1.6/1.6 |
| Without malignant nodules too small to be detected at baseline | 17.0/-/- | 9.4/-/- | 449/-/- | 63/-/- | 1.8/-/- |

*B. Reader profiles, 50 replicates*

| Scenario | Positive T0, % | Positive T1-T9, % | Incidence per 100,000 PY | Short-interval CTs, n | Benign biopsies, n | Benign biopsies per 1,000 routine screens |
|---|---|---|---|---|---|---|
| Human reader | 17.1/15.4/12.6 | 9.7/7.3/7.1 | 585/471/447 | 4,090/6,498/4,302 | 63/122/76 | 1.8/1.6/1.4 |
| AI-assisted reader | 18.3/16.2/13.3 | 10.0/7.5/7.3 | 586/473/447 | 4,267/6,687/4,453 | 65/122/79 | 1.8/1.6/1.5 |
| Perfect detection | 21.2/18.3/14.9 | 11.4/8.6/8.4 | 588/476/449 | 5,109/8,184/5,439 | 77/132/86 | 2.2/1.7/1.6 |

Positivity denotes Lung-RADS category 3 or higher among completed routine screens. T1-T9 screens were pooled within each replicate. Incidence includes all diagnoses over ten years per 100,000 program person-years (PY). Short-interval CTs and benign biopsies count procedures. Perfect detection retains human measurement error. The Mayo model overestimated longitudinal incidence. “Regional bias recentered” indicates that the nodule-presence intercept was recentered to target 60% nodule prevalence in each regional stratum before refitting reader size bias. “Immediate work-up for <8 mm 4B/4X” routes small category 4B/4X nodules directly to biopsy without prior 3-month diagnostic CT reassessment (paired median screen-detected cancer change relative to base: +1.5 US, +1.5 Europe, +1.0 Asia per 10,000). “Slow-growth rule off” disables automatic category 4B assignment for slow growth over three or more examinations (median screen-detected cancers: 187 to 179 US, 248 to 243 Europe, 181 to 179 Asia).

**ESM Table S4.** Evaluation against published NLST values and descriptive cohort comparisons

*A. Published NLST values [9, 42] and descriptive ACR registry check [4]*

| Result | Screen-Sim | Published | Difference | Assessment |
| --- | --- | --- | --- | --- |
| Lung-RADS false-positive rate after baseline, % | 5.37 | 5.30 | +0.07 pp | PASS |
| NLST baseline sensitivity, % | 93.21 | 93.50 | -0.29 pp | PASS |
| Lung-RADS baseline sensitivity, % | 89.38 | 84.90 | +4.48 pp | ACCEPTABLE |
| NLST sensitivity after baseline, % | 89.54 | 93.80 | -4.26 pp | ACCEPTABLE |
| Lung-RADS sensitivity after baseline, % | 83.91 | 78.60 | +5.31 pp | FAIL |
| ACR annual positivity, % | 9.58 | 10.00 | -0.42 pp | Descriptive |
| NLST second-annual-round screen-detected cancer, %[9] | 0.61 | 0.88 | -0.27 pp | Calibration check * |
| Cancer linked to new solid nodules, %[39] | 9.32 | 5.68 | +3.64 pp | Calibration check * |
| Lung-RADS false-positive rate at baseline, %[42] | 14.92 | 12.80 | +2.12 pp | Calibration check * |
| Cancer rate in baseline Lung-RADS 1.0 category 4A, %[42] | 4.47 | 7.10 | -2.63 pp | Descriptive * |
| NLST false-positive rate after baseline, %[42] | 23.08 | 21.80 | +1.28 pp | Calibration check * |
| Interval cancers per 10,000 negative screens[45] | 10.43 | 7.70 | +2.73 | Descriptive * |

* not graded. Evaluation used 10 independent replicates of 26,309 participants for NLST and 10 of 10,000 for ACR (50-replicate median 9.7%, Table 2). A replicate mean within the published 95% confidence interval was graded PASS. Outside that interval, agreement was ACCEPTABLE within ±25% relative to the published value for proportions ≤20% (false-positive rate) or ±5.0 percentage points for sensitivities. Values outside those bounds were graded FAIL. Lung-RADS sensitivity after baseline exceeded the ±5.0 percentage point tolerance by 0.31 percentage points. Calibration and descriptive checks (lower rows) report residual misfits on NLST targets without grades; the new-solid-nodule cancer linkage was estimated in a separate calibration sample (5 × 30,000 participants); the published interval-cancer comparator is 7.7 (95% confidence interval 5.8-10.4) per 10,000 negative screens.[45]

*B. Human-reader medians across 50 replicates and published comparators*

| Setting | Positive T0, % | T0 screen detection, % | All diagnoses in year 1, % | T1 attendance, % | Incidence per 100,000 PY | Published comparison |
| --- | --- | --- | --- | --- | --- | --- |
| US primary | 17.1 | 0.66 | 1.11 | 22.6 | 585 | ACR baseline positivity 17.3%, screen detection 0.56%[4] |
| US 61.2% | 17.1 | 0.66 | 1.11 | 61.4 | 587 | US first return 61.2%[7] |
| US 95% | 17.1 | 0.66 | 1.11 | 95.0 | 602 | NLST CT arm incidence 645 per 100,000 PY[9] |
| Europe, NELSON-type | 14.1 | 0.51 | 0.84 | 92.2 | 447 | NELSON male incidence 558 per 100,000 PY[12] |
| Europe, UKLS-type | 20.5 | 0.60 | 0.99 | 92.5 | 499 | UKLS completed-episode yield 2.11%[13] |
| Europe, MILD-type | 11.4 | 0.45 | 0.82 | 91.9 | 482 | MILD baseline actionable findings 14.3%[14, 17] |
| Asia, ever-smokers | 13.8 | 0.57 | 0.94 | 75.6 | 501 | K-LUCAS baseline positivity 16.4%[19] |
| Asia, never-smokers | 11.2 | 0.40 | 0.68 | 77.6 | 366 | Kang detection 0.45%,[25] TALENT one-year diagnoses 2.65%[21] |

US labels indicate routine adherence assumptions. T1 attendance is among eligible participants. Regional adjustments used source-specific baseline positivity, excluding cancer outcomes. Simulated positivity uses Lung-RADS v2022.[58] Eligibility, definitions, and schedules differ. NELSON-type incidence includes both sexes (men only: 454 per 100,000 PY). Asian never-smoker estimates are exploratory.

**ESM Table S5.** Ten-year nodules, CT examinations, diagnostic work-up, complications, and lung cancers diagnosed outside screening per 10,000 participants

| Output | US primary | Europe | Asia |
| --- | --- | --- | --- |
| Total nodules | 20,985 (20,492-21,393) | 20,968 (20,644-21,434) | 21,298 (20,899-21,587) |
| Documented nodules | 6,652 (6,498-6,825) | 8,588 (8,392-8,837) | 7,157 (6,974-7,319) |
| Documented nodules, on routine screens | 6,503 (6,325-6,660) | 8,519 (8,321-8,752) | 7,070 (6,896-7,232) |
| Documented nodules, on short-interval follow-up CTs only | 153 (131-180) | 77 (59-100) | 86 (66-100) |
| Never documented nodules | 14,327 (13,924-14,624) | 12,373 (12,136-12,634) | 14,146 (13,873-14,330) |
| Routine CT examinations (T0-T9) | 35,556 (35,067-35,960) | 77,454 (77,076-78,065) | 53,197 (52,729-53,537) |
| Short-interval follow-up CT | 4,090 (3,912-4,253) | 6,498 (6,271-6,678) | 4,302 (4,123-4,445) |
| PET/CT | 955 (885-1,004) | 1,573 (1,473-1,676) | 1,089 (1,015-1,152) |
| Biopsies | 167 (147-191) | 263 (226-286) | 178 (154-208) |
| Benign biopsies | 63 (49-75) | 122 (100-143) | 76 (56-97) |
| Benign biopsies per 1,000 routine screens | 1.8 (1.4-2.1) | 1.6 (1.3-1.8) | 1.4 (1.1-1.8) |
| Surgical resections | 132 (119-150) | 183 (163-208) | 131 (117-151) |
| Benign resections | 34 (21-44) | 54 (39-72) | 38 (25-49) |
| Pneumothorax | 44 (30-56) | 67 (52-84) | 47 (31-55) |
| Chest drains | 11 (5-22) | 19 (11-26) | 13 (6-18) |
| Surgical complications | 5 (3-11) | 8 (4-14) | 6 (3-11) |
| Major surgical complications | 2 (0-4) | 2 (0-7) | 2 (0-6) |
| Lung cancers diagnosed outside screening | 332 (293-367) | 191 (165-223) | 232 (215-254) |
| Lung cancers diagnosed outside screening, from simulated nodules | 294 (263-329) | 160 (136-190) | 204 (185-222) |
| Lung cancers diagnosed outside screening, not visible as a nodule | 37 (26-44) | 30 (24-37) | 27 (20-37) |
| Interval cancers (within one year of a negative screen) | 41 (29-53) | 68 (57-84) | 50 (40-63) |

Values are medians (95% simulation range, 2.5th-97.5th percentiles) across 50 human-reader replicates. Medians were calculated separately for each row and may not add up. Procedure and complication counts represent events and may include repeated procedures in the same participant. Benign biopsy counts were uncalibrated and varied with measurement error and small-nodule management (ESM Table S3).

**ESM references**

58. American College of Radiology. Lung CT Screening Reporting and Data System (Lung-RADS) version 2022. Reston: American College of Radiology, 2022.
